# Genome-Wide Association Study of Fetal Hemoglobin Identifies Novel Genetic Loci That Contribute to Clinical Severity in Indian Sickle Cell Anemia Patients

**DOI:** 10.64898/2026.12.13.26370336

**Authors:** Suraj S Nongmaithem, Pasupuleti SKDB Punyasri, Bhanu Teja Korra, Shoma Naskar, Harsha Lad, Archana Wath, Alagu Sankareswaran, D Archana, B Akshitha, A Manisha, Sumit Paliwal, Dipty Jain, Pradeep K Patra, Giriraj R Chandak

## Abstract

**Background:** Fetal hemoglobin (HbF) is a key modifier of clinical phenotype in sickle cell anemia (SCA). Genome-wide association studies (GWAS) in African and European populations have identified numerous HbF-associated variants; however, no such study in Indians exists.

**Method:** We conducted a GWAS of HbF levels in 1,364 Indian SCA patients. Genotypes generated using Global Screening Array were imputed against GenomeAsia reference panel. Variants with INFO score >0.4 and minor allele count ≥ 20 were used for association analysis by linear regression under additive effect of allele B dosage in SNPTEST using the frequentist score method, adjusted for age, sex, study centre, and ten principal components. Conditional joint analysis was performed using GCTA and influence of genetic scores on clinical severity was investigated.

**Result:** GWAS of HbF levels in Indian SCA patients identified 17 genome-wide significant loci (P<5.0×10^−08^) including 14 novel variants. Six of them, *ADGRL4*, gene desert region on chromosome 5, *BUD13*, *CDH8*, near *TMEM235,* and *ZNF14 (*Beta=1.50-4.17, p=4.65×10^−08^ to 4.02×10^−15^) were conditionally independent. The established variants in *HBB*, *BCL11A* and *HBS1L*-*MYB* regions were replicated, but, not the African population-specific variants. Genetic scores of three established variants and 14 novel variants explained 10.7% and 8.2% of phenotypic variance, respectively. All 17 variants together explained 18% phenotypic variance and was inversely associated with SCA clinical severity.

**Conclusions:** This GWAS study, the first in Indian SCA patients, identified novel genetic loci associated with HbF levels while validating established variants. This highlights population-specific genetic architecture regulating HbF levels and potentially modifying clinical severity.

## Introduction

Sickle cell disease (SCD) is a group of inherited disorders caused by mutation in the beta-globin gene which encodes the beta-globin subunit of the adult hemoglobin. The most common mutation is the nonsynonymous substitution at the sixth codon where an A>T nucleotide change replaces amino acid glutamate with valine. This results in formation of sickle hemoglobin (HbS) causing sickle cell anaemia (SCA). The other forms of SCD include sickle cell beta-thalassemia (HbS-ß0, HbS-ß+) and coinheritance of HbS with other hemoglobin variants such as HbC, HbE, and HbD ( Piel et al., 2017; Kato et al., 2018; Kavanagh et al., 2022). The disease is more prevalent in malaria endemic countries including Africa, Mediterranean, Middle East, South and South East Asia (Piel et al., 2017; Kato et al., 2018). However, population migration has led to spreading of the genetic pool in other parts of the world. The Global Burden of Disease of Sickle cell in 2021 reported that nearly 5% of world population is carrier for SCD with 7.74 million SCD cases and an estimated 5,15,000 SCD babies are born every year. Of this, 16% of the total SCD affected babies are born in India, stressing the need for proper disease management at the national and international level (GBD 2021 Sickle Cell Disease Collaborators, 2023).

It is known that the clinical presentation and severity of the disease among the SCD patients is largely heterogeneous, ranging from milder or no complication to a wide range of severe complications including pain, vaso-occlusive crisis, hemolytic anemia, acute chest syndrome, and ischemic multi-organ damage etc., associated with high rate of mortality in both infants and adults (Piel et al., 2017; Sundd et al., 2019). According to the GBD report 2021, total sickle cell disease death ranked at 12^th^ position globally and the highest disease burden was concentrated in India and western and central sub-Saharan Africa (GBD 2021 Sickle Cell Disease Collaborators, 2023). Thus, there is an urgent need to investigate the factors affecting the clinical heterogeneity in SCD patients from these high burden countries. The haplotype structure in *HBB* gene, nutritional status, environmental factors and variations at other genetic loci are known modifiers of the phenotypic variations in the SCD patients (Steinberg and Sebastiani, 2012). Among the genetic modifiers, high fetal hemoglobin (HbF) levels and co-inheritance of alpha-thalassemia reduce the clinical severity (Steinberg and Sebastiani, 2012; Kirkham et al., 2023). HbF is a hemoglobin variant of two alpha subunit encoded by *HBA1* and *HBA2* gene and two gamma subunits encoded by *HBG1* and *HBG2* genes. It interrupts the polymerization of deoxygenated HbS and reduces some of the SCD complications ( Steinberg and Sebastiani, 2012; Piel et al., 2017). The *HBG1* and *HBG2* genes are predominantly expressed during fetal stage but become epigenetically silent after birth. Thus, HbF is the major hemoglobin in fetal RBC during gestation, but is almost completely replaced by adult hemoglobin (HbA, α_2_β_2_) in first few years after birth (Fontana et al., 2023). The HbF levels in normal human adults are nearly 0.5%. However its levels are relatively higher in SCD patients ranging from 5 to 30% (Steinberg, 2020). Genetic studies have identified common haplotypes in *HBB* locus associated with HbF levels. SCD patients with Arab-Indian haplotype showed relatively higher HbF levels compared to others (Steinberg and Sebastiani, 2012). Genome-wide association studies (GWAS) in SCD from African ancestry and global meta-analysis have identified many genetic variants associated with HbF levels (Galarneau et al., 2010; Bhatnagar et al., 2011; Mtatiro et al., 2014; Ilboudo et al., 2025; Wonkam et al., 2025; Guo et al., 2026). The strongest effect and replication across different populations have been found for *HBB* locus on chromosome 11, *HBS1L*-*MYB* locus on chromosome 6, and *BCL11A* locus on chromosome 2. However, no such genome-wide analysis of HbF levels has been done in Indians. Here, we conducted a GWAS of HbF levels in molecularly confirmed 1364 SCA patients coming from different parts of India.

## Methods

### Screening, sample collection and confirmation of disease status

A population-level screening for sickle cell disease was conducted in various districts of three Indian states - Chhattisgarh, Madhya Pradesh, and Maharashtra under the CSIR-Sickle Cell Anaemia Mission Project (Council of Scientific and Industrial Research, Ministry of Science and Technology, Government of India. New Delhi). The districts covered were: Bilaspur and Raipur in Chhattisgarh, Mandla and Dindori in Madhya Pradesh, and Nagpur in Maharashtra. We identified more than 3000 SCD patients, whose genotype was investigated by ARMS-PCR and further confirmed by Sanger sequencing (Chandak et al., 2021). Only sickle cell anemia patients with confirmed HbS mutation were included in the present study. Informed consent was obtained from all the adult SCA patients and from the parents of patients under 18 years of age.

### Genomic DNA Isolation, High Throughput Genotyping and Initial Quality Control

Genomic DNA from blood samples of all SCA patients (collected in the field) was isolated at the CSIR-Centre for Cellular and Molecular Biology (CSIR-CCMB), Hyderabad, using QIAamp 96 DNA QIAcube HT Kit from Qiagen following manufacturer’s instructions. After appropriate Quality Control (QC) related to DNA quantity and quality respectively by Nanodrop spectrophotometer and electrophoresis of the DNA on a 0.8% agarose gel, genome-wide data was generated on 2880 SCA subjects using Illumina Global Screening Array (GSA) V3 as per the standard protocols. Genotype calling was done by Genome Studio by applying self-clustering algorithm, and samples with call rate less than 95% were excluded. QC check for SNPs included, applying Gentrain Score of 0.4, Cluster separation of 0.4, AA mean, AB mean, BB mean, AA dev, AB dev, BB dev and Het excess and all monomorphic and SNPs with call rate less than 95% were excluded from the final dataset. The final QC passed data (N=2714) was exported in Plink format from the Genome Studio.

### Genotype QC and imputation

Using Plink 2.0, we filtered out samples and genotypes with call rate less than 95% and Hardy Weinberg Equilibrium p-value < 1×10^−6^. Related samples were identified by identity-by-descent analysis using the LD-pruned SNP (r2 < 0.2) and for any third degree of relatedness (PI_HAT > 0.125) samples, one sample from each pair (n = 176) was excluded. Principal components were generated on the LD pruned SNPs using *--pca* command in Plink1.9 (Purcell et al., 2007). We also performed population structure analysis with reference ancestral samples representing Ancestral North Indian (ANI), Ancestral South Indian (ASI), Ancestral Austro-Asiatic (AAA) and Ancestral Tibeto-Burman (ATB) from Basu et al. study using 87567 common autosomal variants (Basu et al., 2016).

We imputed the genotype data of 2714 SCA patients using Genome Asia Project as a reference dataset/population in the Michigan Imputation Server (Das et al., 2016; GenomeAsia100K Consortium, 2019). All the indels, multi-allelic SNPs, SNPs with an allele frequency difference > 0.4 (palindromic), allele frequency differences > 0.2 (non-palindromic) and mismatched allele code with the GAsP data were removed prior to imputation. Additionally, flipped SNPs were corrected with the help of the perl script HRC-1000G-check-bim.pl provided in the Will Rayner toolkit (https://www.chg.ox.ac.uk/∼wrayner/tools/) and plink v1.9. Pre-phasing and imputation on 638944 QC passed SNPs was conducted using the Eagle v2.4 and Minimac4 software respectively and SNPs with an imputation accuracy r2 >0.4 were taken forward for association analysis.

### Clinical Phenotype

The participants of the present study belonged to three states in Central India with high SCD prevalence– Chhattisgarh, Madhya Pradesh and Maharashtra. Clinical phenotype data were collected through follow-up camps after molecular confirmation of their SCD status and simultaneously their blood samples were collected at steady state for complete blood profile and biochemical measurements. HbF levels were measured by high-performance liquid chromatography (HPLC) using Bio-Rad Variant II Hemoglobin Testing system. Clinical and biochemical profiling for patients from Chhattisgarh and Madhya Pradesh was conducted at Chhattisgarh Institute of Medical Sciences (CIMS), Bilaspur, while for patients from Maharashtra it was done at Arihant Multispecialty Hospital, Nagpur. For individuals with HbF measurements at more than one timepoint, the earliest value was used for the final analysis. Overall, the HbF data were available on 1364 SCA patients.

### Association analysis

We restricted the GWAS on SCA patients only to avoid any confounding as a result of clinical variation among patients with other hemoglobinopathies. Individuals with HbF levels below 1% were excluded from the analysis. Distribution curve of the HbF levels was calculated and patients with HbF levels more than 6 standard deviations (SD) were excluded. Covariate adjustments were performed by regressing the HbF levels as dependent variable and age, sex, and study centers as independent predictor variables. The residual standardized HbF levels were generated from the above regression equation and used as the phenotype in GWAS analysis. GWAS was run by SNPTest using the linear regression model of additive effect of allele B (risk allele) including first ten principal components as covariates (Marchini and Howie, 2010). We used the frequentist score method to account for uncertainty in the imputed genotypes. Association analyses included only the genetic variants having minor allele count greater than 20 and imputation info score >0.4 (n=7443471 SNPs). Condition joint analysis (COJO) was performed to identify independently associated genetic variants in GCTA (Yang et al., 2011).

### Generation of Genetic Score and Severity Score for Association Analyses

A genetic score (GS) was calculated for each individual by including the allelic status of GWAS significant genetic variants and their respective effect sizes as weights. To account for the wide variation in confidence interval of the effect size, we derived the normalized weight by dividing effect size by standard error for each variant. GS was calculated as follows:

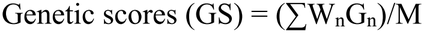

where W_n_ is the weight of the n^th^ variant calculated as the effect size (beta) divided by the variance (SE), G_n_ is the genotype of the n^th^ variant, and M is the number of non-missing allele. We generated three different GS using – (1) only established genetic variants (Known_GS), (2) only novel variants in the study (Novel_GS), (3) combining both established and novel variants (All_GS). An association analysis was conducted by linear regression model using GS as independent variable and residual standardized HbF levels as dependent variable.

We also generated a severity score in a subset of patients on whom detailed clinical follow-up data for at least past two years was available (N=169). Briefly, the severity score of an individual was calculated by summing the weight of each parameter proposed in the Indian specific severity score for SCA patients proposed by Nongmaithem et al. (supplementary table S1) (Nongmaithem et al., 2026).

## Results

### Clinical characteristics of the studied patients and population structure analysis

A total of 2880 SCA patients were recruited from three Indian states – Chhattisgarh, Madhya Pradesh, and Maharashtra in this study. However, HbF levels and other hematological parameters were available only in 1364 samples (724 males and 640 females). The median age of patients was 13 years (interquartile range of 8 to 20 years) (Table 1). Participants from Nagpur centre were relatively younger (median age =8.4 years) compared to those from Bilaspur centre (median age = 14 years, P < 0.001) (Figure 1B and Table 1). Mean HbF level was 20.68% (range = 1.4 - 49.5%). Patients from CIMS, Bilaspur had relatively higher mean HbF levels (20.95±7.28) compared to those from Nagpur (19.04±6.5, P<0.001) (Figure 1A and Table 1). No significant differences in HbF levels were observed between males and females. We noted an inverse association between age and HbF levels [effect size of 0.1% per unit increase of age in years (p = 1.9×10^−4^)]. Since the age and HbF levels were significantly different between the patients from Bilaspur and Nagpur centres, we included the two centres as covariates in the analysis model. The residual standardized HbF levels showed a normal distribution and were used for GWAS analysis (Figure 1C).

**Figure 1:**
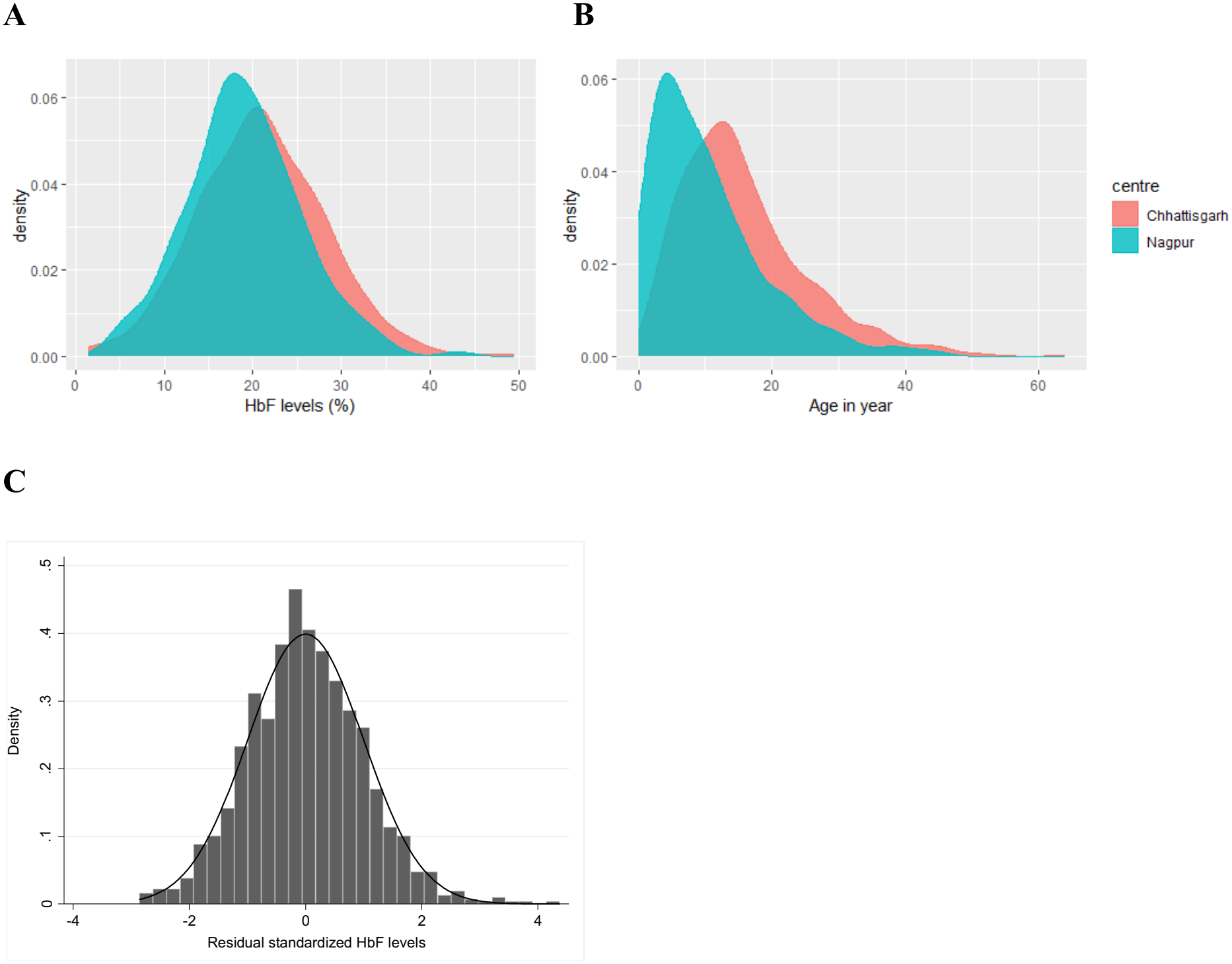
Distribution and the difference between Bilaspur and Nagpur Centres where the HbF levels were measured (A) HbF levels (%), (B) age in years, (C) residual standardized HbF levels after adjusting for age, sex, and two HPLC centres.

**Table 1:** Clinical characteristic of SCA patients from two centres where HbF levels were measured SCA, sickle cell anaemia, HbF, fetal hemoglobin; SD, standard deviation; IQR, inter-quartile range; SE, standard error.

| **Trait** | **Bilaspur Centre (M/F)<br>N=1169 (625/544)** |  | **Nagpur Centre (M/F)<br>N=195 (99/96)** |  | **All (M/F)<br>N=1364 (724/640)** |  | **t-test** |  |
|  | Mean (SD) | Median (IQR) | Mean (SD) | Median (IQR) | Mean (SD) | Median (IQR) | Mean (SE) | p |
|---|---|---|---|---|---|---|---|---|
| **HbF (%)** | 20.95 (7.28) | 20.8 (16-25.6) | 19.04 (6.46) | 18.5 (15.0-23.2) | 20.68 (7.20) | 20.5 (15.8-25.35) | 1.91 (0.55) | 5.73E-04 |
| **Age (years)** | 15.81 (9.51) | 14 (9.0-21.0) | 10.42 (8.5) | 8.4 (3.8-14.3) | 15.04 (9.56) | 13 (8.0-20.0) | 5.38 (0.73) | 1.92E-13 |

In view of patients belonging to different states, we conducted a population structure analysis using the 87567 common autosomal SNPs with the Indian ancestral populations’ data from Basu et al, as described in the methods section. The principal component (PC) plot of the first two PCs – PC1 and PC2 showed that study subjects represented an admixed structure combining Ancestral North Indian, Ancestral South Indian and Ancestral Austro-Asiatic population (Figure 2). Further, several sub-clusters independent of the centre and state of patient recruitment were noted. Hence, we included the first ten principal components as covariates in the genetic association analysis model to correct for population structure.

**Figure 2:**
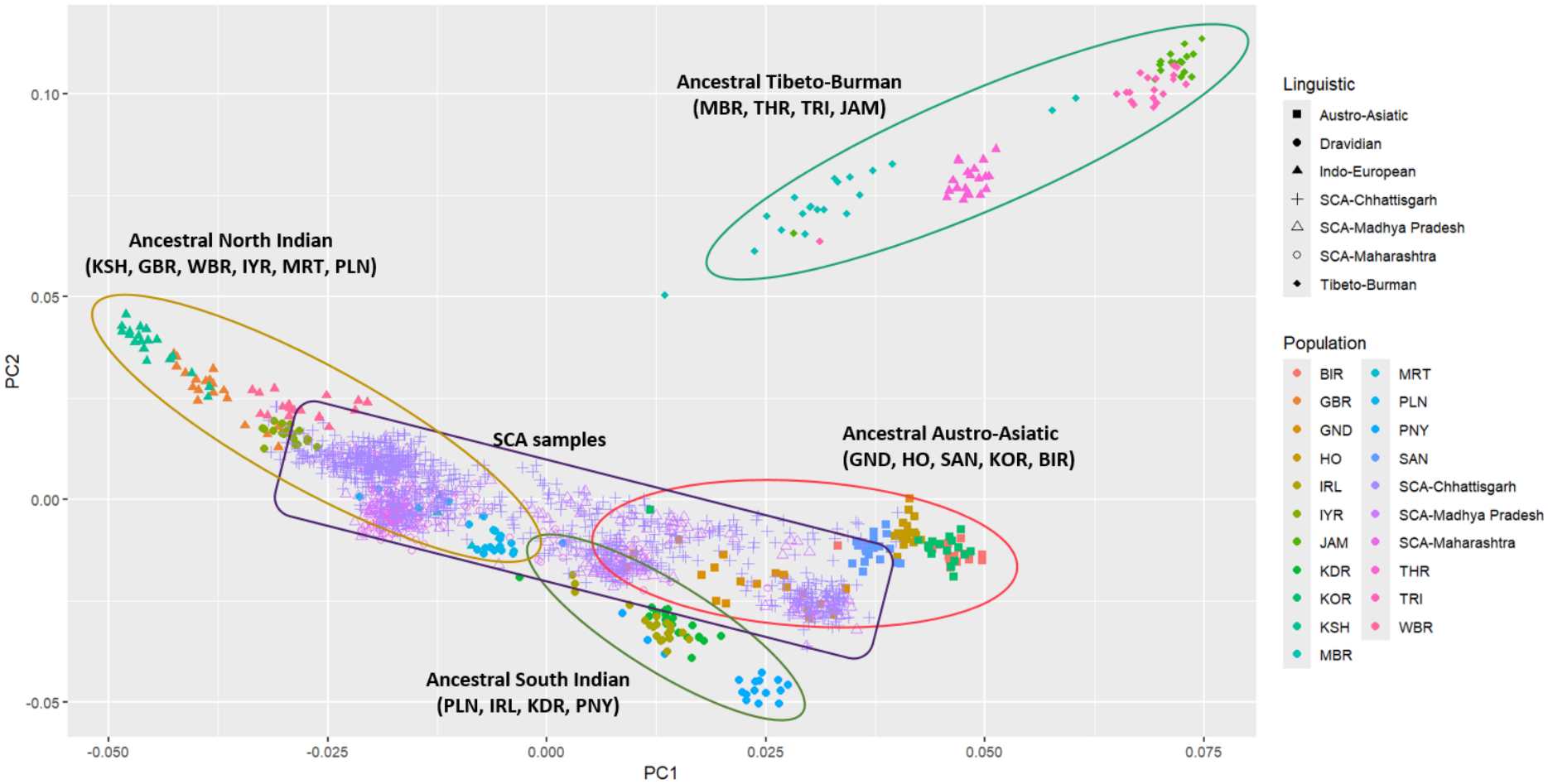
Population structure of SCA samples compared with the data from major Indian diversity samples. The ancestral and linguistic groups were defined based on Basu et al 2016 (Basu et al., 2016). The Indian diversity samples included BIR-Birhor, GBR-Gujarati Brahmin, GND-Gond, HO-Ho, IRL-Irula, IYR-Iyer, JAM-Jamatia, KDR-Kadar, KOR-Korwa, KSH-Khatri, MBR-Manipuri Brahmin, MRT-Maratha, PLN-Pallan, PNY-Paniya, SAN-Santal, THR-Tharu, TRI-Tripuri, WBR-West Bengal Brahmin.

### Genome-wide association analysis identifies novel variants in Indian SCA patients

The quantile-quantile plot with median genomic inflation factor of 1.028 indicated adequate control of genomic structure (Figure 3A). We identified a total of 17 GWAS significant ((p < 5.0×10^−08^) loci associated with HbF levels (Figure 3B and Table 2), of which 14 are novel. The top three loci are the previously established loci, viz. *HBB-HBG* (lead SNP rs2855039, Beta = 0.743, p = 2.34×10^−18^), *BCL11A* (lead SNP rs1427407, Beta = 0.297, p = 3.94×10^−08^) and *HBS1L*-*MYB* regions (lead SNP rs9376091, Beta = 0.472, p = 2.96×10^−09^) (Figure 3B and S1, and Table 2). Of the 14 novel loci, six were also identified as conditionally independent signals by conditional joint (COJO) analysis in GCTA (Table 2). The six novel loci are: *ADGRL4* on chromosome 1 (rs367896846, Beta = 3.52, p = 5.21×10^−09^), gene desert region on chr5:29865258 (rs78813263, Beta = 4.17, p = 2.89×10^−09^), *BUD13* on chromosome 11 (rs75476300, Beta = 1.73, p = 9.0×10^−09^), near *CDH8* on chromosome 16 (rs367786066, Beta = 3.92, p = 4.02×10^−15^), near *TMEM235* on chromosome 17 (rs117389971, effect = 3.02, p = 4.65×10^−08^), and *ZNF14* on chromosome 19 (rs72620571, Beta = 1.50, p = 3.65×10^−09^) (Figure 2C & S2, and Table 2). Eight other GWAS significant novel loci, namely: rs369332621 near *HNRNPR*, rs142036718 in *USH2A*, rs574186552 in *GPR78,* rs61753315 in *CTNND2,* rs371945199 in *MAST4*, rs557975943 in *BNC2*, rs548444781 in CDH23, and rs576290983 in *ALG1* did not pass after COJO analysis (p > 5.0×10^−08^) (Figure 3B and S2 and Table 2).

**Figure 3:**
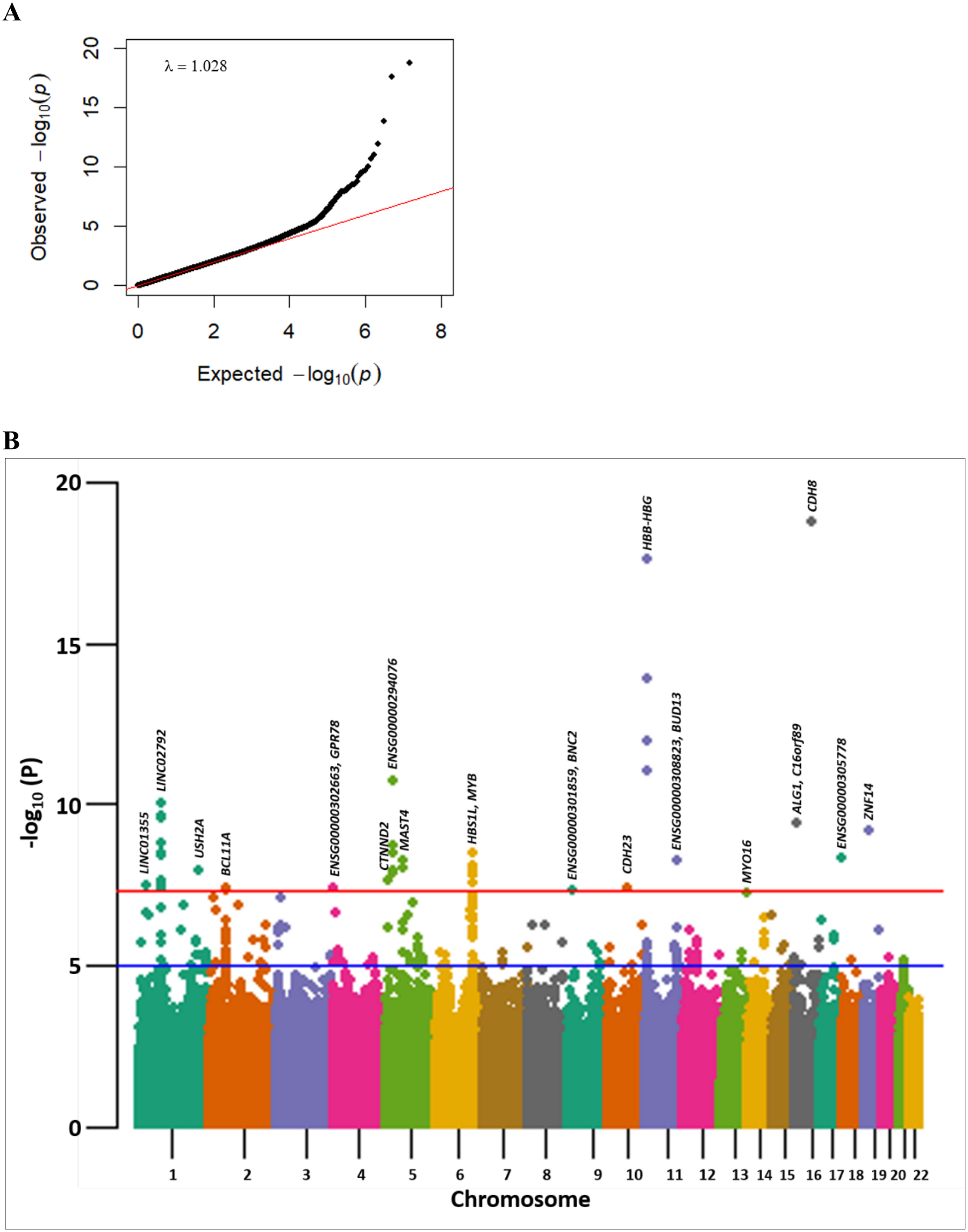
Genome Wide Association Study of HbF levels adjusted for age, sex, two HPLC centres and first ten principal components. **(A)** Quantile-Quantile plot showing observed vs expected –log10 p-value, and **(B)** Manhattan plot showing the variants with their respective chromosome position on x-axis and –log10 p-value on y-axis. The red line in the Manhattan plot indicates the GWAS significant (p<5e-08), and blue line indicates the suggestive association (p<1e-05).

**Table 2:** Genome-wide Association Study of HbF levels in Indian Sickle Cell Anaemia patients (N = 1364)

|  | **CHR** | **BP** | **SNP** | **Gene** | **EA** | **Info** | **EAF** | **Effect** | **SE** | **P** | **P<sub>j</sub>** |
|---|---|---|---|---|---|---|---|---|---|---|---|
| **Known** | 2 | 60718043 | rs1427407 | *BCL11A* | T | 1 | 0.139 | 0.297 | 0.054 | 3.94E-08 |  |
|  | 6 | 135419636 | rs9376091 | *HBS1L, MYB* | T | 0.967 | 0.064 | 0.472 | 0.080 | 2.96E-09 |  |
|  | 11 | 5271671 | rs2855039 | *HBB* | A | 1 | 0.947 | 0.743 | 0.084 | 2.34E-18 |  |
| **Novel** | 1 | 23615730 | rs369332621 | *HTR1D, HNRNPR* | C | 0.524 | 0.012 | 1.917 | 0.346 | 3.01E-08 | 8.84E-07 |
|  | 1 | 79829873 | rs367896846 | *ADGRL4* | T | 0.402 | 0.011 | 3.435 | 0.530 | 9.39E-11 | 5.21E-09 |
|  | 1 | 216269097 | rs142036718 | *USH2A* | A | 0.499 | 0.008 | 3.055 | 0.534 | 1.06E-08 | 6.45E-08 |
|  | 4 | 8562534 | rs574186552 | *GPR78* | A | 0.568 | 0.009 | 2.153 | 0.393 | 4.16E-08 | 2.14E-07 |
|  | 5 | 11118351 | rs61753315 | *CTNND2* | G | 0.546 | 0.007 | 1.734 | 0.310 | 2.19E-08 | 5.84E-08 |
|  | 5 | 29865258 | rs78813263 |  | T | 0.430 | 0.007 | 4.153 | 0.619 | 1.89E-11 | 2.89E-09 |
|  | 5 | 66189604 | rs371945199 | *MAST4* | A | 0.413 | 0.013 | 2.862 | 0.490 | 5.36E-09 | 2.12E-07 |
|  | 9 | 16882709 | rs557975943 | *BNC2* | C | 0.470 | 0.012 | 2.371 | 0.434 | 4.75E-08 | 5.53E-07 |
|  | 10 | 73325053 | rs548444781 | *CDH23* | A | 0.463 | 0.010 | 3.184 | 0.579 | 3.78E-08 | 4.68E-07 |
|  | 11 | 116580869 | rs75476300 | *BUD13* | C | 0.735 | 0.008 | 1.713 | 0.294 | 5.45E-09 | 9.00E-09 |
|  | 16 | 5109990 | rs576290983 | *ALG1* | T | 0.565 | 0.008 | 4.215 | 0.674 | 3.98E-10 | 5.86E-08 |
|  | 16 | 62269908 | rs367786066 | *CDH8* | T | 0.658 | 0.009 | 3.920 | 0.434 | 1.63E-19 | 4.02E-15 |
|  | 17 | 76290433 | rs117389971 | *TMEM235* | A | 0.533 | 0.008 | 3.021 | 0.516 | 4.90E-09 | 4.65E-08 |
|  | 19 | 19818057 | rs72620571 | *ZNF14* | T | 0.462 | 0.026 | 1.494 | 0.242 | 6.27E-10 | 3.65E-09 |
| **Genetic Score (GS)** |  |  |  |  | **Mean (SD)** |  | **R<sup>2</sup>** | **Effect** | **SE** | **P** |  |
| **Known_GS** |  |  |  |  | 18.27 (5.03) |  | 0.107 | 0.074 | 0.006 | 2.49E-35 |  |
| **Novel_GS** |  |  |  |  | 1.21 (3.06) |  | 0.082 | 0.092 | 0.008 | 3.81E-27 |  |
| **All_GS** |  |  |  |  | 19.48 (5.96) |  | 0.179 | 0.077 | 0.004 | 2.66E-60 |  |

The grey shaded rows represent conditionally independent significant variants from COJO anaylsis. Known\_GS – genetic score of established three variants; Novel\_GS – genetic score using 14 identified novel variants; All\_GS – genetic score using all 17 variants. EA – effect allele, Info – imputation info score, EAF – effect allele frequency, Effect – effect size, SE – standard error, P – p-value from GWAS analysis, P<sub>j</sub> – p-value from conditional analysis in GCTA, SD – standard deviation, R<sup>2</sup> – variance explained.

### Dissecting the established and previously reported HbF-associated loci

We investigated the status of previously reported HbF-associated genetic variants from the Global Meta-analysis and African study (Table 3)(Guo et al., 2026; Ilboudo et al., 2025). Out of 178 genetic variants from fourteen windows (Supplementary table 2 in original study), 118 variants were present in the QC data (Guo et al., 2026). We replicated the association signals in *BCL11A*, *AFF3*, *HBB*, and *HBS1L*-*MYB* region (p < 0.01) (Table 3); however, the reported variants from two windows – *LINC02144*, and *LINC00517* were absent in this study. Further, none of the variants from African study (Ilboudo et al., 2025) were replicated in our study (Table 3), indicating a unique genetic architecture for HbF levels in Indians. We observed wide differences in effect allele frequencies between the reported and in the present study at majority of variants, indicating possible population specific role of these variants.

**Table 3.**
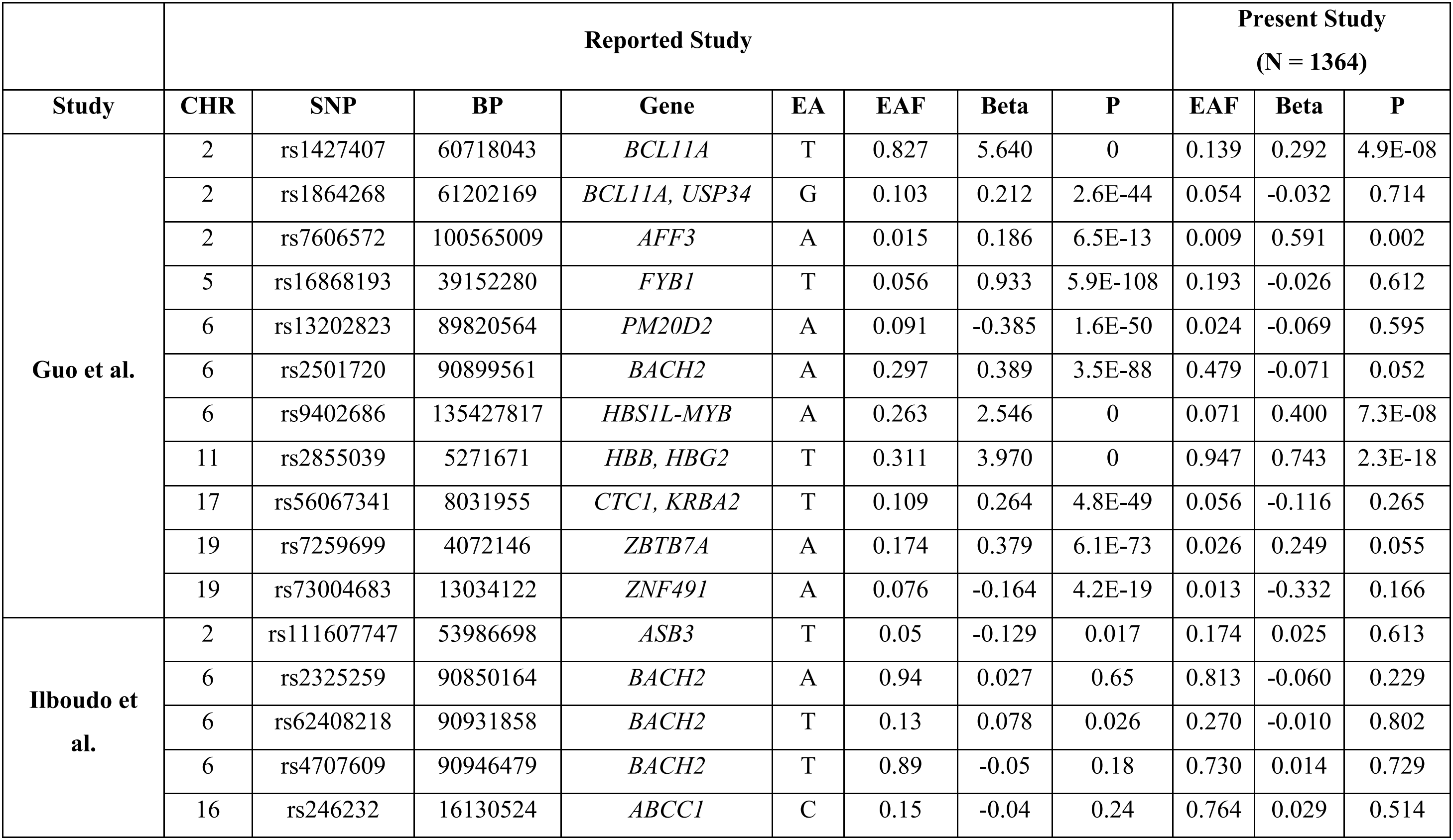
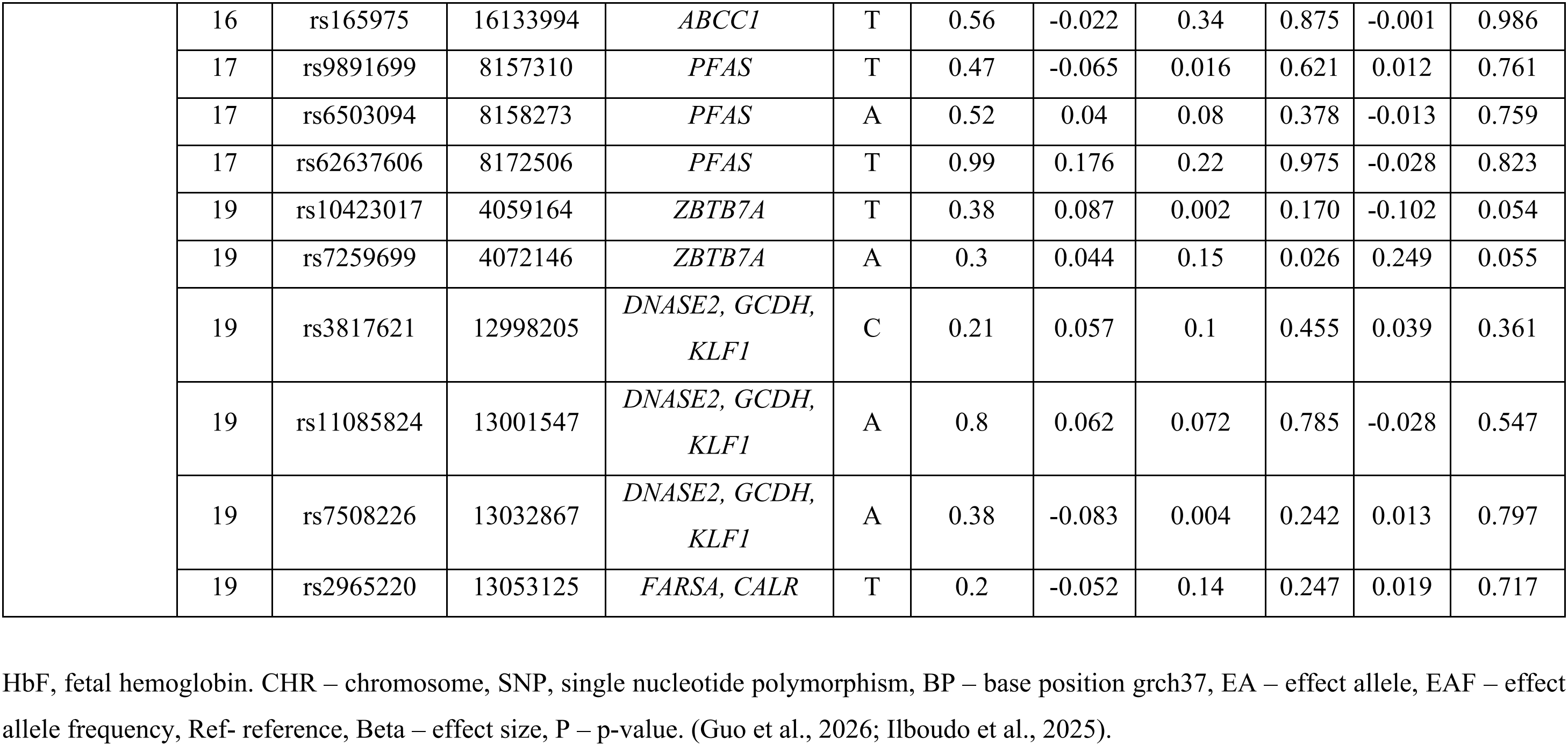
Status of previously reported HbF associated genetic variants in the present study.

|  | **Reported Study** |  |  |  |  |  |  |  | **Present Study<br>(N = 1364)** |  |  |
| **Study** | **CHR** | **SNP** | **BP** | **Gene** | **EA** | **EAF** | **Beta** | **P** | **EAF** | **Beta** | **P** |
|---|---|---|---|---|---|---|---|---|---|---|---|
| **Guo et al.** | 2 | rs1427407 | 60718043 | *BCL11A* | T | 0.827 | 5.640 | 0 | 0.139 | 0.292 | 4.9E-08 |
|  | 2 | rs1864268 | 61202169 | *BCL11A, USP34* | G | 0.103 | 0.212 | 2.6E-44 | 0.054 | -0.032 | 0.714 |
|  | 2 | rs7606572 | 100565009 | *AFF3* | A | 0.015 | 0.186 | 6.5E-13 | 0.009 | 0.591 | 0.002 |
|  | 5 | rs16868193 | 39152280 | *FYB1* | T | 0.056 | 0.933 | 5.9E-108 | 0.193 | -0.026 | 0.612 |
|  | 6 | rs13202823 | 89820564 | *PM20D2* | A | 0.091 | -0.385 | 1.6E-50 | 0.024 | -0.069 | 0.595 |
|  | 6 | rs2501720 | 90899561 | *BACH2* | A | 0.297 | 0.389 | 3.5E-88 | 0.479 | -0.071 | 0.052 |
|  | 6 | rs9402686 | 135427817 | *HBS1L-MYB* | A | 0.263 | 2.546 | 0 | 0.071 | 0.400 | 7.3E-08 |
|  | 11 | rs2855039 | 5271671 | *HBB, HBG2* | T | 0.311 | 3.970 | 0 | 0.947 | 0.743 | 2.3E-18 |
|  | 17 | rs56067341 | 8031955 | *CTC1, KRBA2* | T | 0.109 | 0.264 | 4.8E-49 | 0.056 | -0.116 | 0.265 |
|  | 19 | rs7259699 | 4072146 | *ZBTB7A* | A | 0.174 | 0.379 | 6.1E-73 | 0.026 | 0.249 | 0.055 |
|  | 19 | rs73004683 | 13034122 | *ZNF491* | A | 0.076 | -0.164 | 4.2E-19 | 0.013 | -0.332 | 0.166 |
| **Ilboudo et al.** | 2 | rs111607747 | 53986698 | *ASB3* | T | 0.05 | -0.129 | 0.017 | 0.174 | 0.025 | 0.613 |
|  | 6 | rs2325259 | 90850164 | *BACH2* | A | 0.94 | 0.027 | 0.65 | 0.813 | -0.060 | 0.229 |
|  | 6 | rs62408218 | 90931858 | *BACH2* | T | 0.13 | 0.078 | 0.026 | 0.270 | -0.010 | 0.802 |
|  | 6 | rs4707609 | 90946479 | *BACH2* | T | 0.89 | -0.05 | 0.18 | 0.730 | 0.014 | 0.729 |
|  | 16 | rs246232 | 16130524 | *ABCC1* | C | 0.15 | -0.04 | 0.24 | 0.764 | 0.029 | 0.514 |
|  | 16 | rs165975 | 16133994 | *ABCC1* | T | 0.56 | -0.022 | 0.34 | 0.875 | -0.001 | 0.986 |
|  | 17 | rs9891699 | 8157310 | *PFAS* | T | 0.47 | -0.065 | 0.016 | 0.621 | 0.012 | 0.761 |
|  | 17 | rs6503094 | 8158273 | *PFAS* | A | 0.52 | 0.04 | 0.08 | 0.378 | -0.013 | 0.759 |
|  | 17 | rs62637606 | 8172506 | *PFAS* | T | 0.99 | 0.176 | 0.22 | 0.975 | -0.028 | 0.823 |
|  | 19 | rs10423017 | 4059164 | *ZBTB7A* | T | 0.38 | 0.087 | 0.002 | 0.170 | -0.102 | 0.054 |
|  | 19 | rs7259699 | 4072146 | *ZBTB7A* | A | 0.3 | 0.044 | 0.15 | 0.026 | 0.249 | 0.055 |
|  | 19 | rs3817621 | 12998205 | *DNASE2, GCDH, KLF1* | C | 0.21 | 0.057 | 0.1 | 0.455 | 0.039 | 0.361 |
|  | 19 | rs11085824 | 13001547 | *DNASE2, GCDH, KLF1* | A | 0.8 | 0.062 | 0.072 | 0.785 | -0.028 | 0.547 |
|  | 19 | rs7508226 | 13032867 | *DNASE2, GCDH, KLF1* | A | 0.38 | -0.083 | 0.004 | 0.242 | 0.013 | 0.797 |
|  | 19 | rs2965220 | 13053125 | *FARSA, CALR* | T | 0.2 | -0.052 | 0.14 | 0.247 | 0.019 | 0.717 |

HbF, fetal hemoglobin. CHR – chromosome, SNP, single nucleotide polymorphism, BP – base position grch37, EA – effect allele, EAF – effect allele frequency, Ref- reference, Beta – effect size, P – p-value. (Guo et al., 2026; Ilboudo et al., 2025).

### Functional relevance of novel GWAS significant variants

Regional association plots of three established and fourteen novel loci showing the genomic positions of GWAS-significant variants associated with HbF levels in SCA patients in Indians (Figure S1 and S2) (Pruim et al., 2010). We then performed in-silico functional analysis of the novel variants in FIVEx database for expression and splice QTL, and phenome-wide association (PheWAS) in Open Target database (Koscielny et al., 2017; Kwong et al., 2022). The conditionally independent variant, rs117389971 on chromosome 17 was identified as an eQTL with *SYNGR2*, *TK1*, *BIRC5* and *TMC6* genes; variant on chromosome 19 rs72620571 showed as an eQTL with *LPAR2*, *GMIP*, and *TSSK6* genes (p < 0.01) in the immune cells. None of the fourteen novel variants showed any significant association in PheWAS analysis. Further, the colocalization status of the gene mapped to the novel GWAS variants were investigated. Six genes *HNRNPR*, *HTR1D*, *ADGRL4*, *MAST4*, *CDH23*, and *BUD13* were showing strong evidence of colocalization (H3>0.8) with blood cell traits including hemoglobin levels, hematocrit, mean corpuscles and platelet volume, red cell distribution width, and blood cell counts (Table S2).

### Genetic score, variance explained and severity score

We also investigated the cumulative effect of GWAS significant genetic variants on HbF levels by generating three different genetic scores (GS) (Figure 4A). The Known-GS, calculated using 3 established variants from *BCL11A*, *HBB*, and *HBS1L*-*MYB* showed significant association with HbF levels (p = 2.5×10^−35^), and explained about 10.7% of total phenotypic variance of HbF levels (Table 2 and Figure 4B). Interestingly, the fourteen novel variants from the present study (Novel-GS) accounted for ∼8% of variation in HbF levels (p = 3.8×10^−27^) (Table 2 and Figure 4C), making the combined effect of both established and novel variants (All-GS; n=17) explain ∼18% of total phenotypic variance of HbF levels (p = 2.7×10^−60^) (Table 2 and Figure 4D). We further tested the association between All-GS and the Indian Sickle cell severity score generated using 16 clinical and biochemical parameters on a subset of patients (N= 169) (Table S1). The severity score ranged from 0 to 125, with a score of zero indicating a mild clinical presentation with increasing scores representing more clinical complications (Table 4). We noted a significant inverse association between GS and severity score and the highest effect was observed with Known-GS (effect = -1.12, p = 0.013), and All-GS (effect = -0.98, p = 0.014). Novel-GS had a lower effect but directionally consistent insignificant association (effect = -0.39, p = 0.59) (Figure 5 and Table 4). Overall, the Indian SCA patients with genetically determined higher HbF showed lower clinical severity.

**Figure 4:**
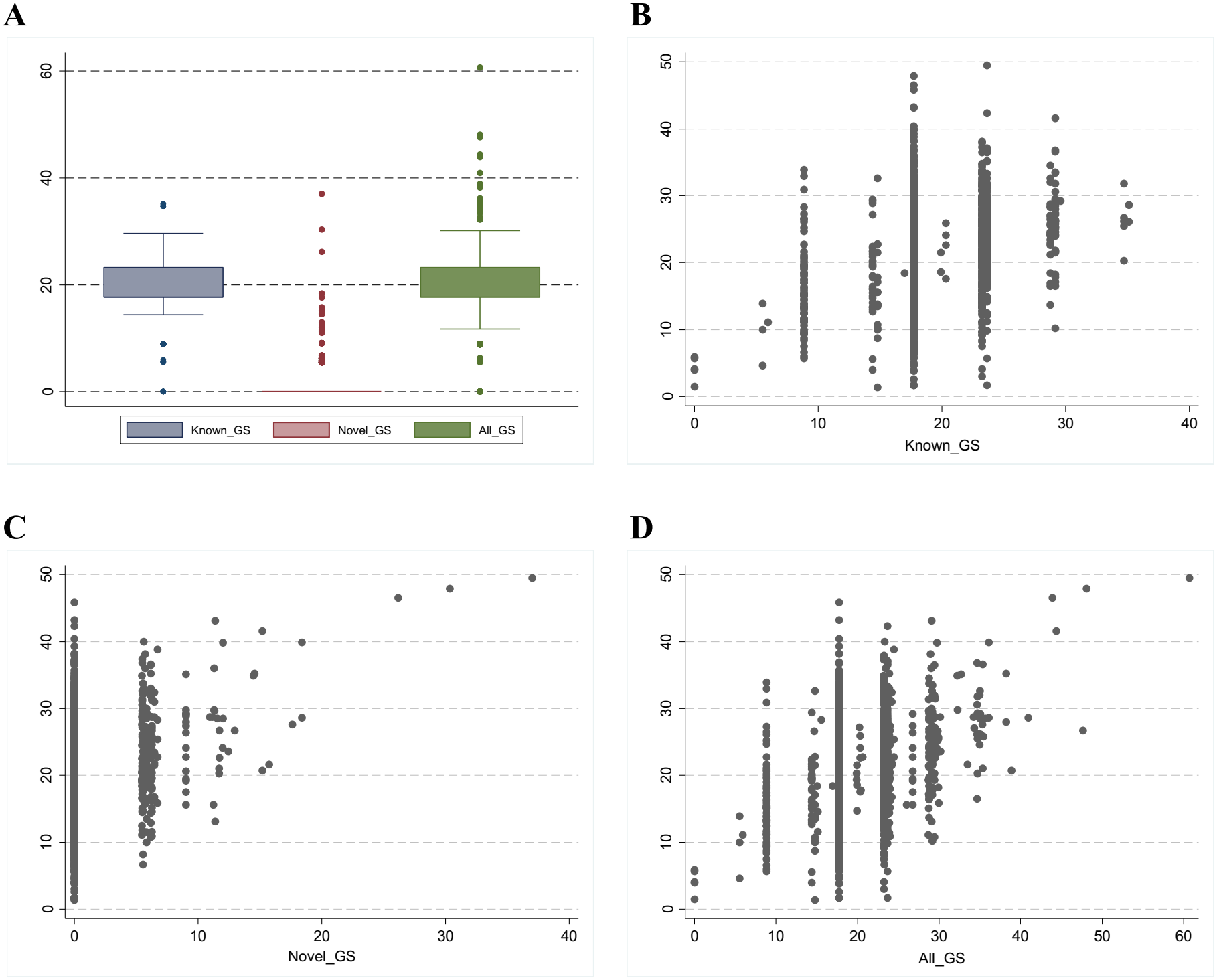
Genetic scores and their correlation with HbF levels-**(A)** box plot showing the distribution of different genetic scores (GS) – known GS, novel GS and all GS. Scattering plot of HbF levels and genetic score **(B)** established genetic variants from *BCL11A*, *HBS1L*-*MYB*, and *HBB* regions, **(C)** HbF associated novel genetic variants identified from the present study, **(D)** genetic score all the genetic variants including established and novel variants.

**Figure 5:**
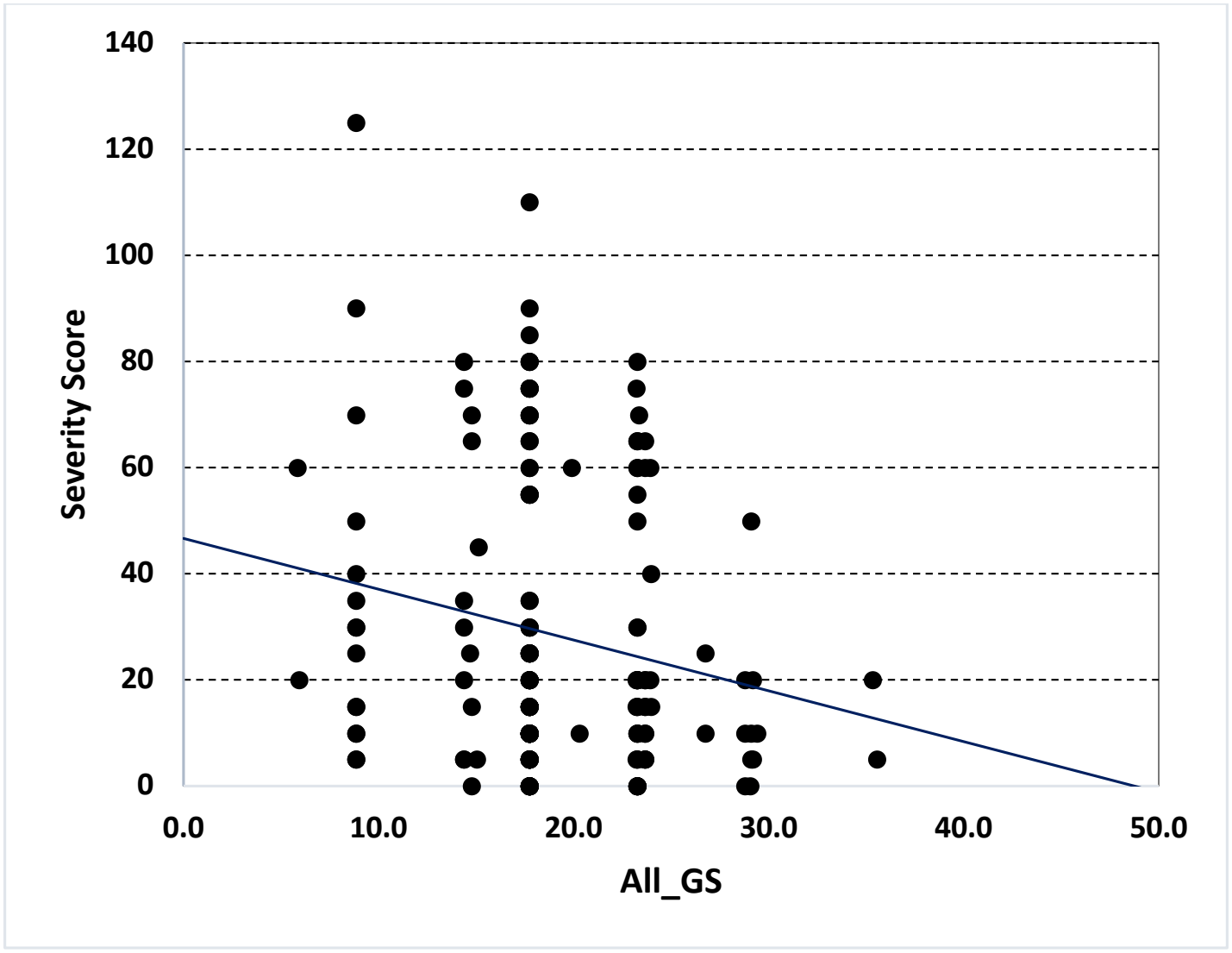
Scattering plot showing inverse relationship between severity score and genetic score

**Table 4:** Association analysis between HbF genetic score and severity score.

| **Variable** | **N** | **Mean** | **SD** | **Min** | **Max** |
|---|---|---|---|---|---|
| **Severity Score** | 169 | 28.40 | 27.19 | 0 | 125 |
| **Known_GS** | 169 | 17.89 | 4.65 | 0 | 29.19 |
| **Novel_GS** | 169 | 1.19 | 2.94 | 0 | 14.50 |
| **All_GS** | 169 | 19.08 | 5.36 | 5.85 | 35.58 |
|  | **N** | **Effect** | **SE** | **P** | **R<sup>2</sup>** |
| **Known_GS** | 169 | -1.118 | 0.444 | 0.013 | 0.037 |
| **Novel_GS** | 169 | -0.387 | 0.715 | 0.589 | 0.002 |
| **All_GS** | 169 | -0.957 | 0.385 | 0.014 | 0.036 |

HbF, fetal hemoglobin, Known\_GS – genetic score of established three variants; Novel\_GS – genetic score using 14 identified novel variants; All\_GS – genetic score using all 17 variants. SD – standard deviation, R<sup>2</sup> – variance explained.

## Discussion

Fetal hemoglobin is the most important inherited modifier of disease severity in sickle cell anemia. Indian have a very high prevalence of SCA, yet the genetic architecture regulating HbF has been studied predominantly in African and European populations. In this study, we performed the first genome-wide association analysis of HbF levels in a large cohort of Indian patients with molecularly confirmed SCA. Our findings demonstrate that while the major HbF regulatory pathways are shared across ancestries, a substantial proportion of HbF regulation in Indians is influenced by population-specific genetic variants. These observations highlight the importance of conducting genetic studies in underrepresented populations rather than extrapolating findings from other ancestries.

Consistent with previous genome-wide association studies, we replicated the association of three well-established HbF associated regions - the β-globin gene cluster *HBB/HBG*, *BCL11A*, and *HBS1L-MYB* intergenic region (Galarneau et al., 2010; Bhatnagar et al., 2011; Mtatiro et al., 2014; Ojewunmi et al., 2024; Wonkam et al., 2025; Guo et al., 2026). These loci have consistently emerged across multiple populations as the major regulators of HbF levels. It was previously noted that majority of the Indian patients carry at least one copy of the Arab-Indian (AI) haplotype HBG2-Xmn1 polymorphism (rs7482144A) (Bhanushali et al., 2015). Although, this variant was not present in our data, the sentinel variant (rs2855039) in the *HBB-HBG2* gene was present in strong LD with the AI haplotype in South Asians in 1000 Genomes Phase 3 data.

Our study identified 14 novel loci of which six were conditionally independent genetic signals reaching genome-wide significance (conditional p < 5×10^−08^), and eight additional suggestive signals (conditional p < 1×10^−06^). Notably, the population-specific signals identified in African were not replicated in our study (Ilboudo et al., 2025). We also observed differences in effect allele frequencies with more than 5% difference in majority of the variants between the Indian SCA patients and other reported studies. These findings suggest that, although the major biological pathways regulating the fetal-to-adult haemoglobin switch are broadly conserved across populations, the genetic architecture underlying HbF variation may be population-specific. Differences in allele frequencies, haplotype backgrounds, linkage disequilibrium patterns, and the distribution of independent regulatory variants may contribute to differences in HbF levels across ancestral populations. It also underscores the importance of population-specific genetic studies to identify relevant HbF-associated variants, refine their functional interpretation, and improve our understanding of the genetic determinants of disease severity in diverse populations.

Although the causal genes underlying the newly identified loci could not be definitively established, several nearby genes have not been previously implicated in HbF regulation. Nevertheless, their known biological functions, especially involvement in erythropoiesis, haematopoietic homeostasis, or related regulatory processes strongly suggest that they may represent plausible candidate genes. The eQTL gene with the novel variant rs117389971 on chromosome 17 – thymidine kinase 1 (*TK1*), plays a crucial role in hematopoiesis by regulating the production of deoxythymidine triphosphate (dTTP), a key nucleotide required for DNA synthesis and repair (Austin et al., 2012). It was previously reported to have a role in megaloblastic anemia (Hooton and Hoffbrand, 1976). The eQTL genes on chromosome 19 with rs72620571 – *LPAR2* and *GMIP* play crucial role in erythropoiesis, red cell differentiation, hematopoietic stem cell function and myeloid development (Lin et al., 2016; Niederkorn and Starczynowski, 2017). The other associated or nearest genes to the novel variants such as *HTR1D*, *GPR78*, *CDH8*, and *TMEM235* are related to hematopoiesis or stem cell maintenance ( Wey et al., 2012; Fouquet et al., 2019; Tu et al., 2021; Zhang et al., 2022). Previously, the study by Cato LD, et al also showed that genetic variations impacting HbF levels overlapped with various other blood cell phenotypes (Guo et al., 2026). There was significant positive genetic correlation between HbF levels and Hb levels, blood cell counts including WBC, RBC and platelet counts, whereas, significant negative genetic correlation was observed with mean corpuscular volume, and mean corpuscular hemoglobin. The above evidences suggested that many of the novel identified variants and their associated genes are involved in hematopoiesis and other blood cell related functions. While the precise mechanisms remain to be established, these observations indicate that HbF regulation likely extends beyond the canonical HbF regulatory network and involves broader pathways controlling erythroid development and cellular homeostasis. Functional validation of these loci will be necessary to determine their contribution to HbF regulation.

An important observation from our study is that the combined effect of the newly identified variants substantially increased the proportion of HbF variability explained beyond the established loci alone. It was reported that the variants in the above mentioned three regions, *HBB/HBG2*, *BCL11A* and *HBS1L-MYB* explained about 24-50% of the total variance of HbF levels in African and African-American population (Galarneau et al., 2010; Thein et al., 2009). However, we found that the GS (Genetic Score) from variants in these regions explained only about 11% of total phenotypic variance of HbF levels which is much lower than in Africans. The GS of the novel identified variants explained about 8% and combining all of the variants explained about 18% of the total HbF variance indicating a large proportion of genetic contribution are yet to be identified in SCA patients. This finding illustrates the highly polygenic nature of HbF regulation, in which numerous variants of modest individual effect collectively contribute to the phenotype. Despite this improvement, a large proportion of HbF variation remains unexplained, suggesting that additional common variants, rare variants, structural variants, epigenetic mechanisms, and environmental influences also contribute to HbF regulation.

Another clinically relevant finding was the inverse relationship between the genetic HbF score and disease severity. Individuals genetically predisposed to higher HbF levels generally exhibited milder clinical manifestations, consistent with the well-established protective role of HbF in inhibiting hemoglobin S polymerization. This observation supports the biological validity of the identified variants and indicates that cumulative genetic information may better reflect disease modifying potential than individual variants alone. Although further validation in independent cohorts is required, genetic HbF scores may eventually contribute to risk stratification, prediction of disease severity, and identification of patients who may benefit most from HbF-inducing therapies.

Our findings also have important implications for precision medicine in sickle cell disease. Current genetic predictors of HbF have largely been derived from African ancestry populations, and their performance may be suboptimal in genetically distinct populations such as Indians. Incorporating population-specific variants into predictive models could improve the accuracy of HbF prediction and facilitate personalized approaches to disease management. Moreover, several of the newly identified loci may represent novel therapeutic targets for pharmacological HbF induction, particularly if future functional studies demonstrate direct roles in erythroid differentiation or globin gene regulation.

The major strength of this study is the large, well-characterized cohort of molecularly confirmed Indian SCA patients recruited from multiple regions with standardized HbF measurements. This represents the first comprehensive effort to define the genetic architecture of HbF in Indian patients using a genome-wide approach. The inclusion of patients from different geographical regions also increases the generalizability of our findings within the Indian population. This study has certain limitations. Although the sample size is the largest reported for Indian SCA patients, additional cohorts will be required to validate the newly identified loci, especially those with suggestive significance. Clinical severity analysis was available only for a subset of patients, limiting the power to evaluate genotype-phenotype relationships comprehensively. Information regarding hydroxyurea exposure, treatment adherence, and longitudinal HbF measurements was also limited. However, most of the patients on whom this analysis was done were on hydroxyurea treatment which means there is a possibility of treatment-related genetic interactions and we did not check this effect. Finally, functional characterization of the identified variants was beyond the scope of the present study and requires future investigation.

In conclusion, this study provides the first comprehensive genome-wide characterization of genetic determinants of HbF levels in Indian patients with sickle cell anemia. While confirming the central role of the established *HBB/HBG*, *BCL11A*, and *HBS1L-MYB* loci, we identified multiple novel population-specific genetic variants that expand the current understanding of HbF regulation. These findings emphasize the importance of ancestry-specific genetic studies, provide new insights into the molecular basis of HbF regulation, and establish a foundation for future functional studies and precision medicine approaches in sickle cell disease.

## Acknowledgements

The authors sincerely acknowledge all SCA patients and their families who participated in this study despite the challenges and suffering associated with the disease. The authors also express their gratitude to the supporting staff, field workers from the various study centres, and CSIR-CCMB staff who travelled extensively and contributed to the organisation and implementation of patient care camps under the CSIR-Sickle Cell Anaemia Mission. Their dedicated efforts and contributions were invaluable to the successful completion of this study.

The authors also gratefully acknowledge the authors of Basu et al. (2016) for generously sharing the Indian Ancestral Population genotype data used for population structure analysis.

## Data Availability Statement

The summary association statistics from the genome-wide data presented in this study are available from the corresponding authors upon reasonable request.

---

**Figure S1:**
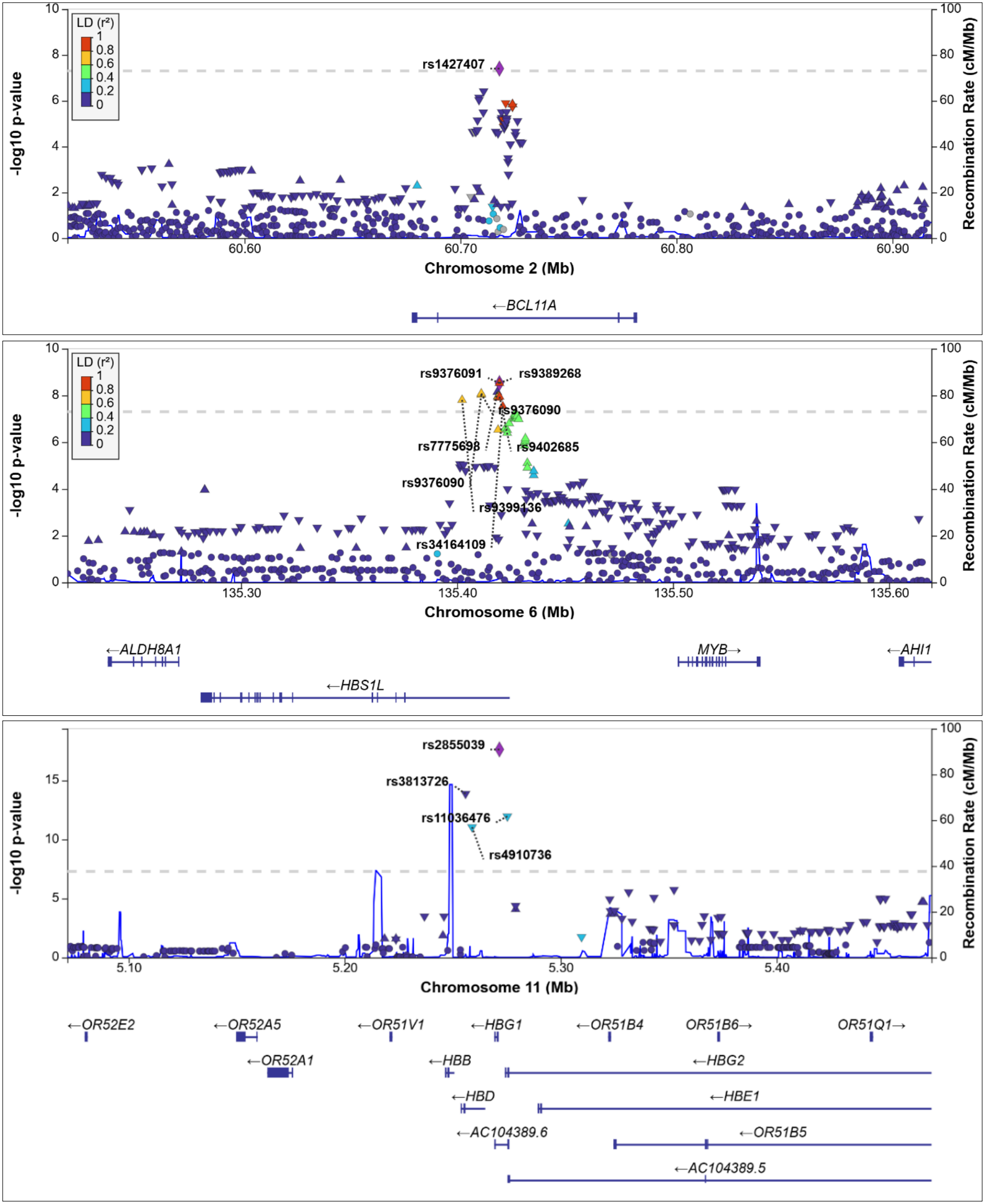
Regional plots of three established genetic loci – *BCL11A, HBS1L-MYB* and *HBB* region. The dash line indicated the GWAS significant p-value < 5×10^−8^. The colour indicates the Linkage Disequilibrium (LD) between the index SNP using the 1000 Genome Phase 3 South Asian population as a reference population.

**Figure S2:**
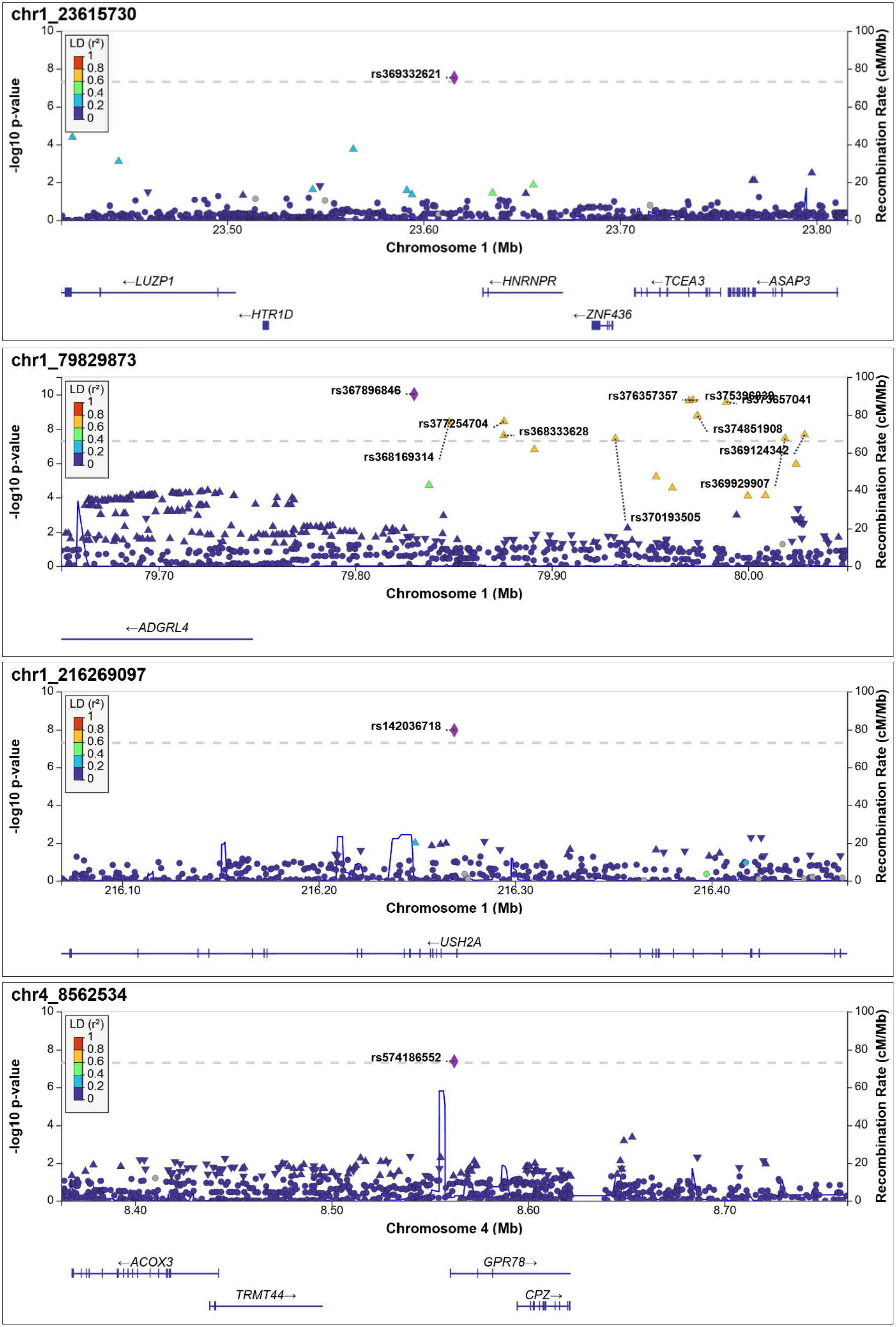
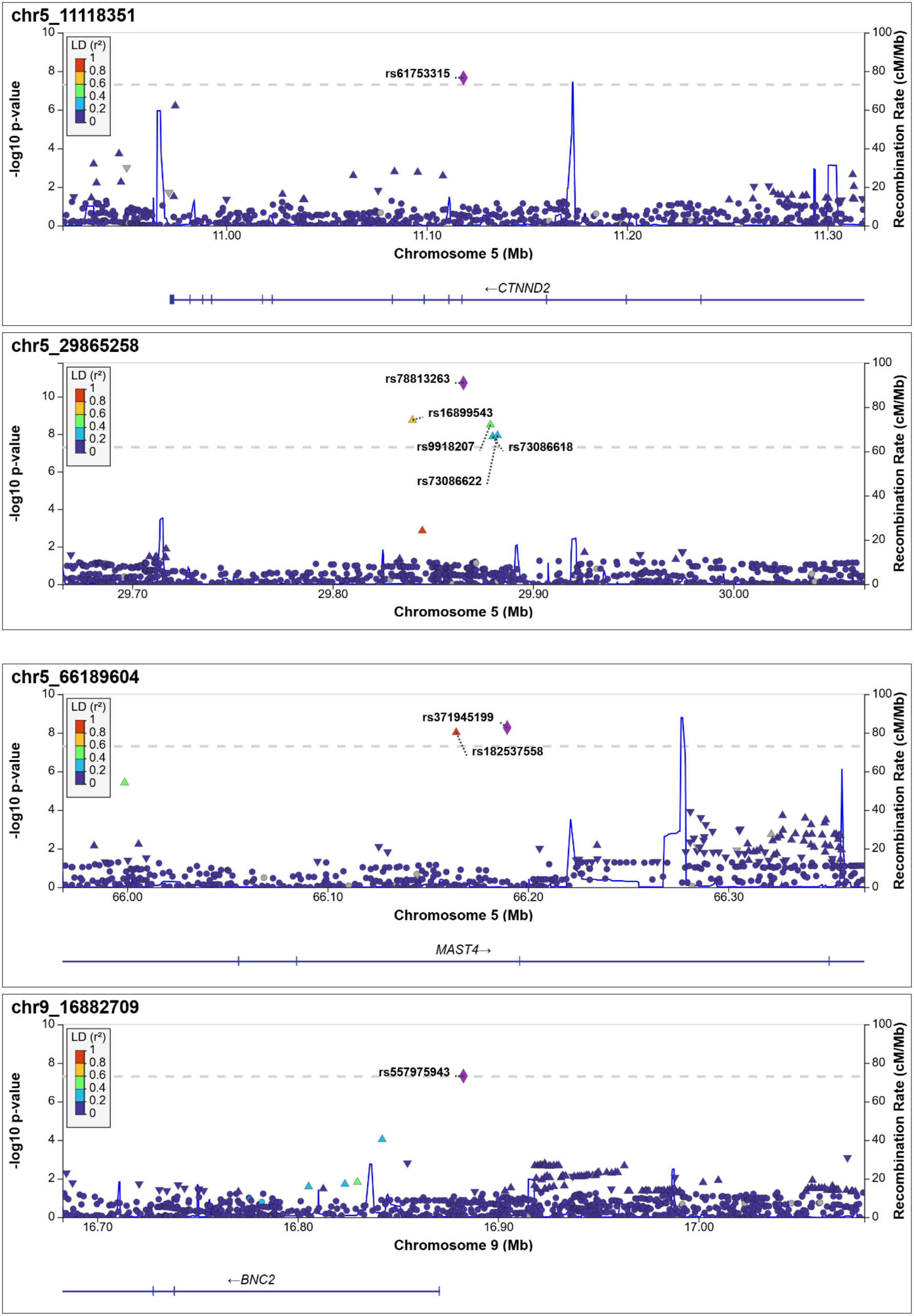
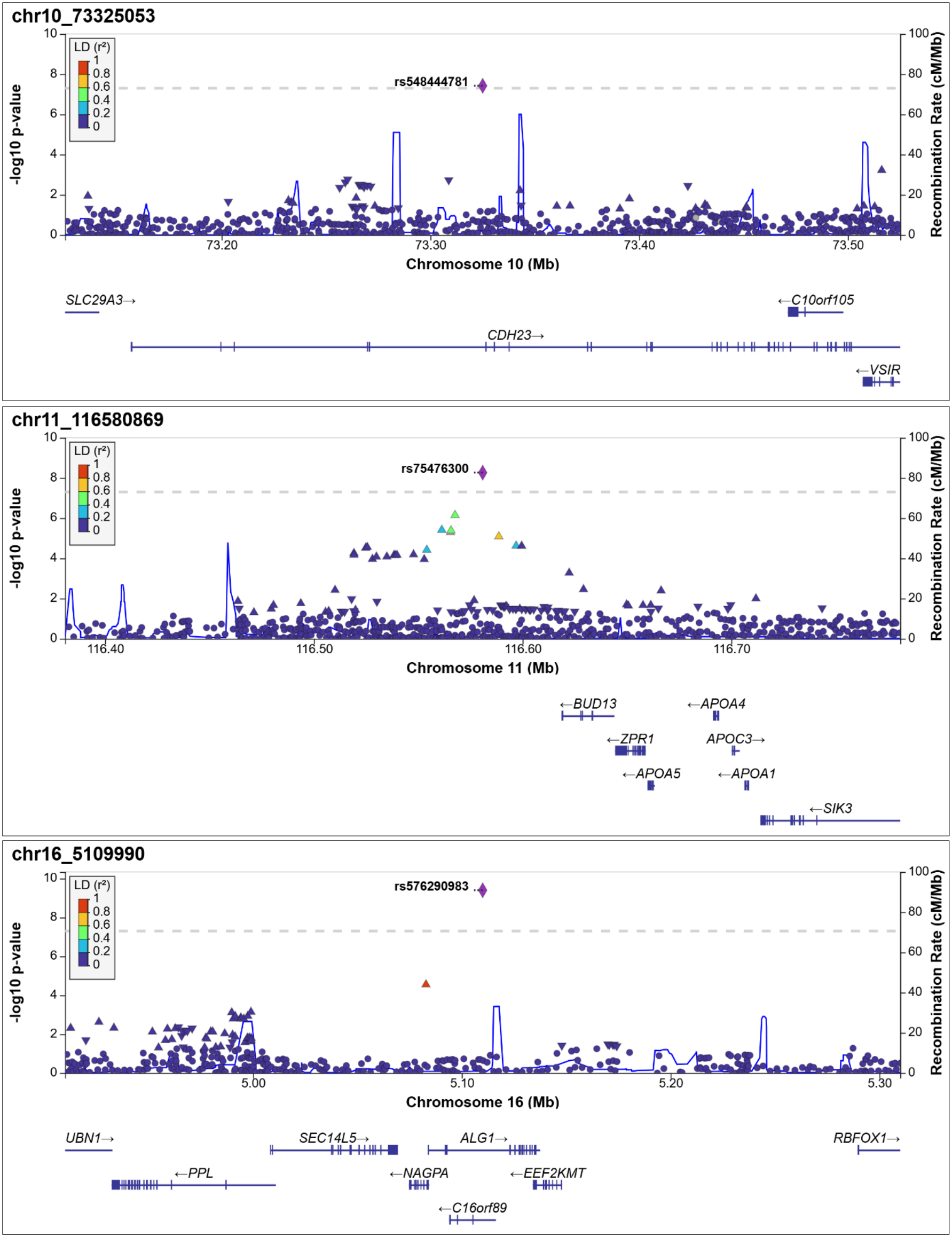
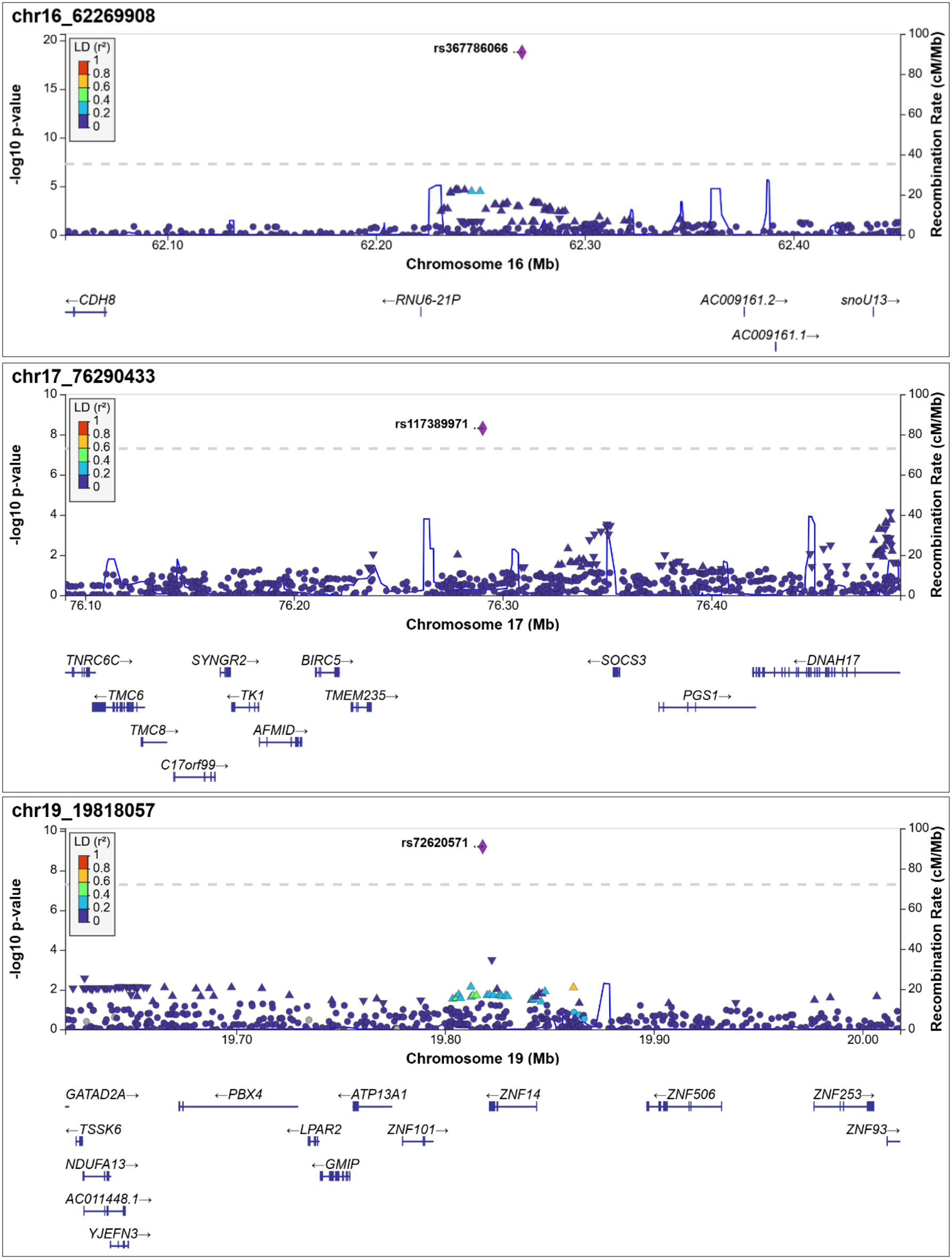
Regional plots of fourteen genome-wide association study (GWAS)-significant novel genetic loci associated with HbF levels. The dashed line indicate the GWAS significant p-value < 5×10^−8^ from the primary analysis. The colour indicates the LD between the index SNP and other variants. The 1000 Genome Phase 3 South Asian population data was used as the reference population.

**Table S1:**
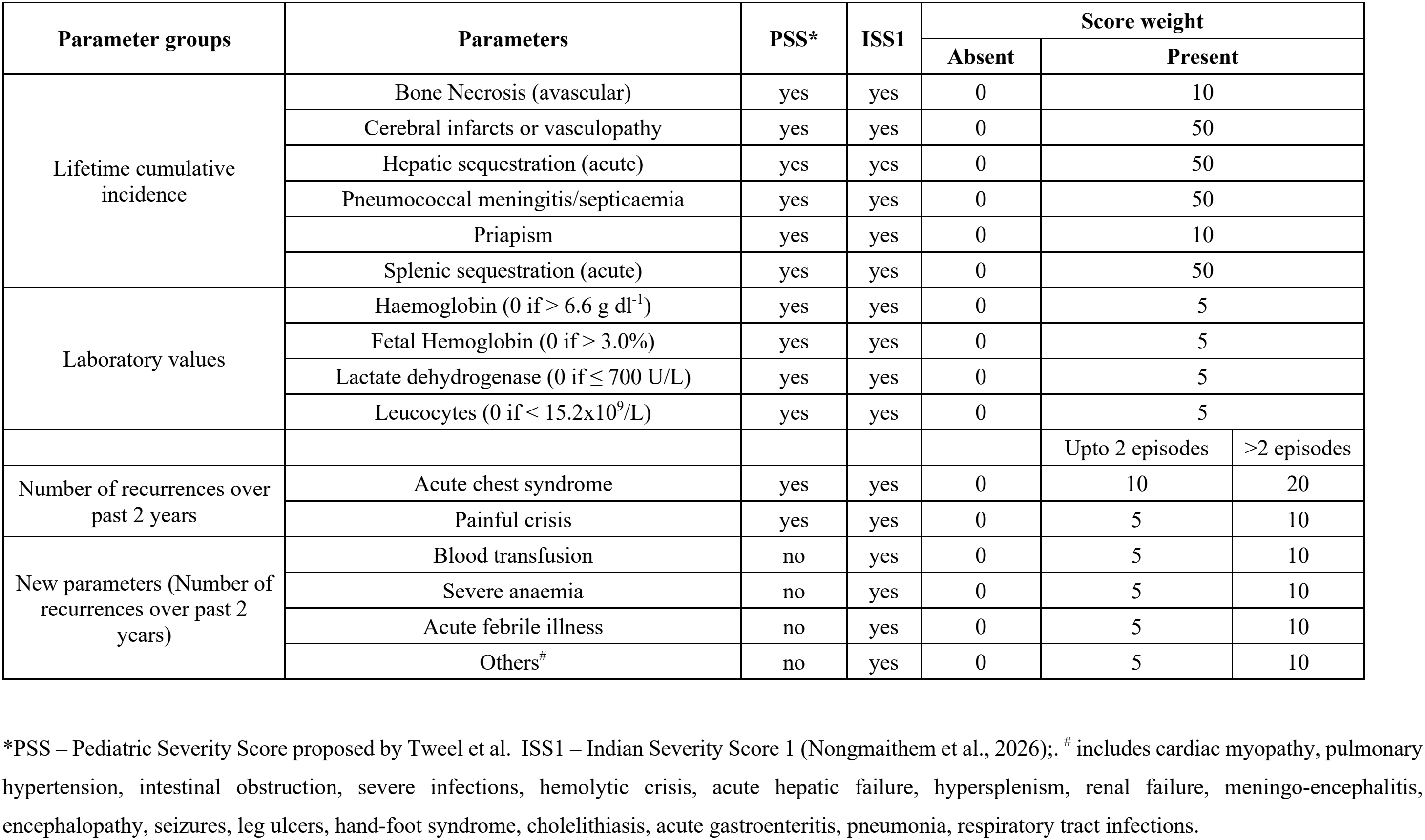
The parameters included in different severity scores and their respective weights.

| **Parameter groups** | **Parameters** | **PSS\*** | **ISS1** | **Score weight** |  |  |
|  |  |  |  | **Absent** | **Present** |  |
|---|---|---|---|---|---|---|
| Lifetime cumulative incidence | Bone Necrosis (avascular) | yes | yes | 0 | 10 |  |
|  | Cerebral infarcts or vasculopathy | yes | yes | 0 | 50 |  |
|  | Hepatic sequestration (acute) | yes | yes | 0 | 50 |  |
|  | Pneumococcal meningitis/septicaemia | yes | yes | 0 | 50 |  |
|  | Priapism | yes | yes | 0 | 10 |  |
|  | Splenic sequestration (acute) | yes | yes | 0 | 50 |  |
| Laboratory values | Haemoglobin (0 if > 6.6 g dl<sup>-1</sup>) | yes | yes | 0 | 5 |  |
|  | Fetal Hemoglobin (0 if > 3.0%) | yes | yes | 0 | 5 |  |
|  | Lactate dehydrogenase (0 if ≤ 700 U/L) | yes | yes | 0 | 5 |  |
|  | Leucocytes (0 if < 15.2x10<sup>9</sup>/L) | yes | yes | 0 | 5 |  |
|  |  |  |  |  | Upto 2 episodes | >2 episodes |
| Number of recurrences over past 2 years | Acute chest syndrome | yes | yes | 0 | 10 | 20 |
|  | Painful crisis | yes | yes | 0 | 5 | 10 |
| New parameters (Number of recurrences over past 2 years) | Blood transfusion | no | yes | 0 | 5 | 10 |
|  | Severe anaemia | no | yes | 0 | 5 | 10 |
|  | Acute febrile illness | no | yes | 0 | 5 | 10 |
|  | Others<sup>#</sup> | no | yes | 0 | 5 | 10 |

\*PSS – Pediatric Severity Score proposed by Tweel et al. ISS1 – Indian Severity Score 1 (Nongmaithem et al., 2026);. <sup>#</sup> includes cardiac myopathy, pulmonary hypertension, intestinal obstruction, severe infections, hemolytic crisis, acute hepatic failure, hypersplenism, renal failure, meningo-encephalitis, encephalopathy, seizures, leg ulcers, hand-foot syndrome, cholelithiasis, acute gastroenteritis, pneumonia, respiratory tract infections.

